# Ensemble learning substantially improves genetic risk prediction in East Asians

**DOI:** 10.64898/2026.11.28.26368984

**Authors:** Thomas Giardina, Yuntao Xia, Noor Siddiqui

## Abstract

Polygenic scores (PGS) are powerful tools for predicting complex traits and diseases, but their predictive performance remains lower in non-European populations. Growing East Asian genome-wide association studies (GWAS), improved PGS methods, and increasingly diverse biobanks offer opportunities to close this gap. Here, we leveraged these advances to maximize PGS performance in East Asian populations. We developed separate European and East Asian PGS for seven diseases and two quantitative traits using population-specific GWAS meta-analyses. We then ensembled the two PGS for each phenotype and evaluated their performance in All of Us and the UK Biobank. On average, the ensemble PGS achieved more than 25% higher R^2^ than the population-specific PGS and nearly twice the R^2^ of two recently published East Asian PGS. These findings suggest that East Asian GWAS have reached a sweet spot for ensemble learning. East Asian PGS are now strong enough for ensemble PGS to outperform European PGS, but incorporating European PGS still substantially improves predictions over East Asian PGS alone.

## Introduction

Most human complex diseases have highly polygenic genetic architecture. ^1^ The high dimensionality and weak effect size of genetic variation underlying disease etiology create statistical challenges in effective risk stratification using genetic information. Polygenic scores (PGS) have emerged as a powerful tool for predicting complex traits and diseases. ^2–4^ These scores capture an individual’s genetic predisposition by summing the small estimated effects of many single-nucleotide polymorphisms (SNPs), where the weights are derived from large genome-wide association studies (GWAS). They are broadly used in genetic epidemiological research^5,6^ and increasingly applied in clinical settings.^4,7,8^

A known limitation of PGS is its poor portability across populations. ^9,10^ GWAS have been conducted predominantly in individuals of European ancestry,^11^ and predictive accuracy of PGS generally decreases as the genetic distance between the training and target populations increases. ^12,13^ This decline reflects differences in genetic architecture across populations, including allele frequencies, linkage disequilibrium (LD) patterns, and potentially causal effect sizes. ^11,14^ As a result, PGS for individuals of non-European ancestry have substantially lower predictive accuracy and clinical utility.

One promising avenue for improving PGS portability is the growing availability of GWAS from non-European populations. ^15–18^ For example, biobank cohorts including Biobank Japan,^15^ Taiwan Biobank, ^19^ the Taiwan Precision Medicine Initiative, ^16^ the Korean Genome and Epidemiology Study,^17^ and China Kadoorie Biobank^18^ have contributed hundreds of thousands of individuals in recent GWAS meta-analyses, substantially improving statistical power for genetic discovery in the East Asian population. Based on these advances, recent studies have developed and benchmarked population-specific PGS with improved prediction accuracy in East Asians across several common diseases. ^20,21^ However, East Asian GWAS remain substantially smaller than their European counterparts, limiting the current PGS performance.

Recent advances in PGS methodologies also offer new opportunities to improve prediction in non-European populations. ^20,22–26^ For example, PRS-CSx jointly estimates SNP effects using multiple population-specific GWAS. ^24^ PolyPred+ uses multiple population-specific GWAS in addition to functional annotations to estimate causal SNP effects. ^25^ A more recent method, SBayesRC, incorporates functional annotations for better prioritization of causal variants and has demonstrated improved predictive performance to PRS-CSx and PolyPred+ in cross-ancestry benchmarks.^23^ Two central ideas play important roles in these recent PGS methods. First, joint modeling of GWAS of genetically correlated traits has increased the effective sample size of genetic discovery and improved the accuracy of downstream PGS.^22,27,28^ Second, cross-ancestry ensemble learning combines multiple PGS derived from population-specific GWAS into a single score, with weights optimized using data from the target population. ^24,26^ It has proven to overcome low portability of European-based scores and insufficient power of ancestry-matched PGS. Almost every recent multi-ancestry PGS method uses some form of ensemble learning. ^26,29,30^

Furthermore, the growth of large, ancestrally diverse biobanks such as the All of Us Research Program ^31,32^ has made systematic PGS optimization and benchmarking increasingly feasible. Their large non-European cohorts not only increase GWAS sample sizes but also provide the data needed to optimize ensemble weights and independently validate predictive performance.

Here, we combine large-scale population-specific GWAS meta-analysis, joint analysis of genetically correlated traits, and cross-ancestry ensemble learning to improve polygenic prediction in individuals of East Asian ancestry. We construct European- and East Asian-specific PGS, leveraging several of the largest biobank cohorts in the world (see **Methods**). We combine these scores using weights optimized in East Asian individuals from All of Us and evaluate their predictive performance in independent East Asian validation cohorts from All of Us and UK Biobank,^33^ benchmarking against the individual population-specific scores. ^20,21^ We find that integrating advances in GWAS datasets, multi-trait analysis, PGS construction, and rigorous benchmarking substantially improves PGS performance across multiple phenotypes, potentially expanding the clinical utility of PGS for individuals of East Asian ancestry.

## Results

### Study overview

We employed a comprehensive approach to construct PGS (**Figure 1**). We considered 15 complex phenotypes for which Orchid offers PGS in individuals of European ancestry, along with height as an additional benchmark (**Supplementary Table 1**). We excluded Alzheimer’s disease, celiac disease, and type 1 diabetes because Orchid’s current PGS for these conditions incorporate substantial non-additive *APOE* and HLA effects that are beyond the scope of this study. We also required at least 50 cases in our All of Us East Asian validation cohort for each disease. This resulted in the selection of nine phenotypes: seven diseases (asthma, atrial fibrillation, breast cancer, coronary artery disease, hypertension, psoriasis, and type 2 diabetes) and two continuous traits (body-mass index and height).

**Figure 1.**
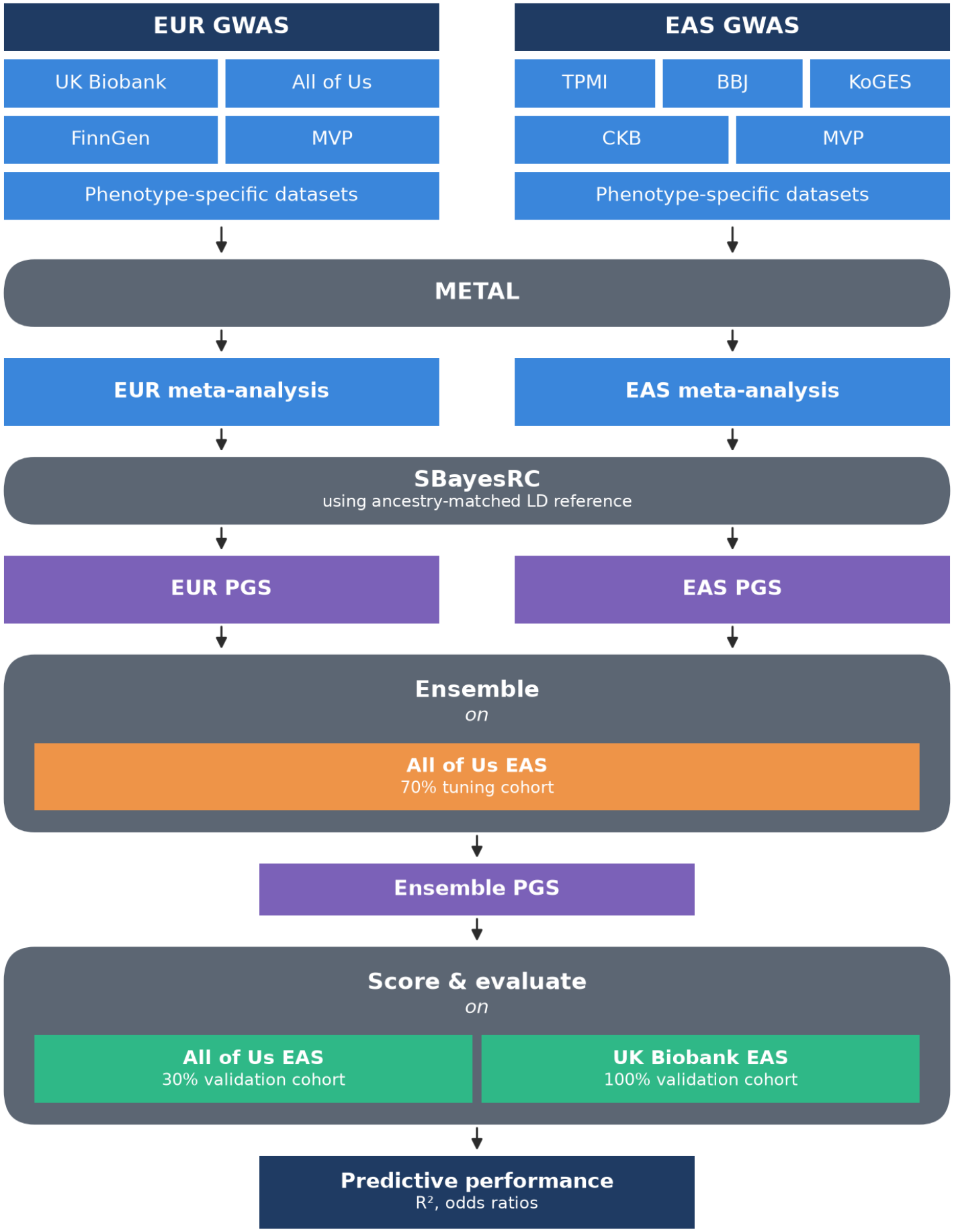
Study design and PGS development workflow. European and East Asian GWAS were meta-analyzed separately. For four phenotypes, MTAG was used to incorporate GWAS of related continuous traits (see **Supplementary Figure 1** for the MTAG workflow). SBayesRC was applied to each meta-analysis using ancestry-matched imputed LD references to generate European and East Asian PGS. The two PGS were combined into an ensemble score, with weights optimized on 70% of the All of Us East Asian cohort. Predictive performance was evaluated in the held-out 30% of the All of Us East Asian cohort and the UK Biobank East Asian cohort. EUR: European; EAS: East Asian; KoGES: Korean Genome and Epidemiology Study; TPMI: Taiwan Precision Medicine Initiative; BBJ: Biobank Japan; CKB: China Kadoorie Biobank; MVP: Million Veteran Program.

For each phenotype, we performed population-stratified GWAS meta-analyses within the European and East Asian ancestry groups, pooling summary statistics from UK Biobank^33^, All of Us ^31,32^, FinnGen ^34^, and the Million Veteran Program ^35^ for the European meta-analyses, and from the Taiwan Precision Medicine Initiative ^16,20^, Biobank Japan^15^, the Korean Genome and Epidemiology Study ^17^, China Kadoorie Biobank^18^, and the Million Veteran Program for the East Asian meta-analyses. We also incorporated public GWAS that are independent from these cohorts where available (**Supplementary Table 2**). Four diseases (coronary artery disease, asthma, hypertension, and type 2 diabetes) have well-established associations with continuous traits.^36–39^ Large-scale GWAS data were available for several of these traits, enabling their incorporation through MTAG^22^ (**Methods**). We trained SBayesRC ^23^ within each ancestry using population-stratified GWAS summary statistics and ancestry-matched LD references, yielding separate European and East Asian PGS. We then combined the two into an ensemble PGS, with weights optimized using 70% of the All of Us East Asian cohort.

We evaluated the ensemble PGS (R^2^ and odds ratios) in the held-out 30% of All of Us East Asian cohort and in the full UK Biobank East Asian cohort. The validation cohorts were never used in GWAS meta-analyses, cross-trait joint modeling, or PGS ensemble learning. We describe the detailed approaches in **Methods** and illustrate the entire workflow in **Figure 1**.

### Ensemble PGS substantially improves prediction performance in East Asians

We evaluated the ensemble PGS in East Asian participants from All of Us and UK Biobank. For each phenotype, we compared the ensemble scores with their constituent European and East Asian SBayesRC models and, where available, as well as PGS from two recent studies: Chen et al. ^20^ and Jung et al. ^21^, which developed PGS focusing on the East Asian population (**Figure 2**). Our ensemble PGS outperformed the Chen et al. PGS in both cohorts for all eight phenotypes they cover. It also outperformed the Jung et al. PGS for all five overlapping phenotypes in All of Us and all four evaluated in UK Biobank (excluding asthma due to training overlap; **Methods**). Finally, our approach outperformed the East Asian SBayesRC model for all nine phenotypes in both cohorts and the European SBayesRC model for six of nine phenotypes in All of Us and seven of nine in UK Biobank.

**Figure 2.**
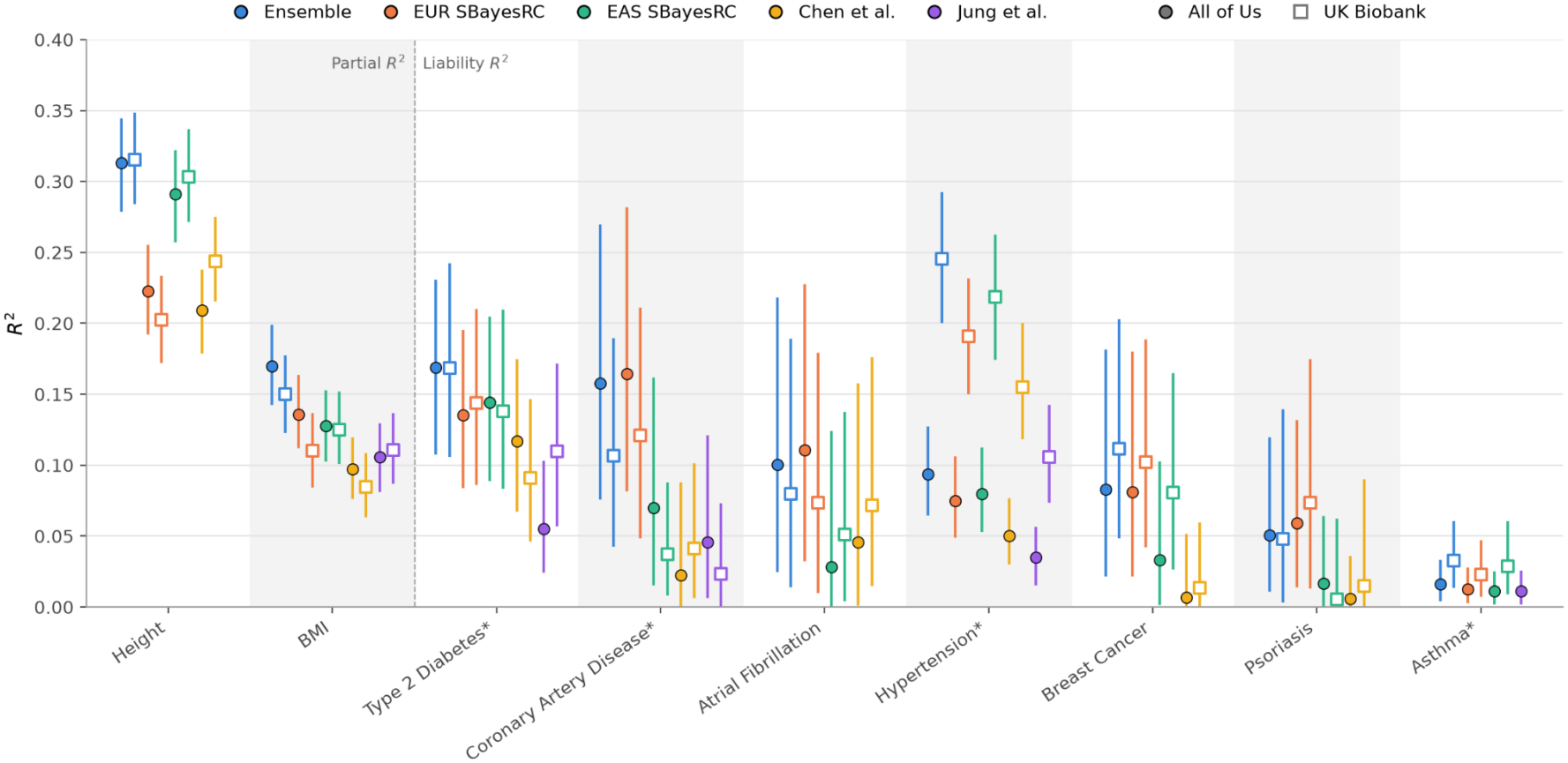
Comparison of ensemble, population-specific, and external PGS models. PGS R^2^ values in the All of Us East Asian validation cohort and UK Biobank East Asian cohort are shown as filled circles and open squares, respectively. Intervals illustrate 95% bootstrap confidence intervals. We report partial R^2^ for continuous traits and liability-scale R^2^ for binary traits. For each phenotype, we show the selected Chen et al. and Jung et al. models as described in **Methods**. Chen et al. did not develop a PGS for asthma, and Jung et al. developed PGS for only five of our phenotypes. The Jung et al. asthma model was not evaluated in the UK Biobank because of overlap between the UK Biobank validation cohort and the model’s training data. Asterisks indicate phenotypes whose GWAS summary statistics were augmented with related continuous traits using MTAG. See **Supplementary Note 1** for discussion of results without MTAG. EUR: European; EAS: East Asian.

Overall, our ensemble PGS demonstrated superior performance across phenotypes compared to the population-specific SBayesRC PGS, Chen et al. models, and Jung et al. models. On average, the ensemble PGS achieved more than 25% higher R^2^ than the population-specific SBayesRC PGS and nearly twice the R^2^ of the two recently published East Asian PGS (**Figure 3**). This was consistent in both All of Us and UK Biobank and across three approaches averaging results across traits: the mean, median, and mean weighted by the validation set’s effective sample size (**Supplementary Table 3**). The European SBayesRC models came closest, but the ensemble score still outperformed them by 26.2% in UK Biobank and 34.4% in All of Us, based on the weighted mean. The magnitude of this improvement varies substantially across phenotypes and depends on the relative performance of the population-specific PGS. We discuss this relationship in detail in **Supplementary Note 2**. While the ensemble score was typically equal to or better than the other PGS, it was worse for coronary artery disease, atrial fibrillation, and psoriasis (**Supplementary Table 4**). This is likely because these phenotypes had imprecise weight estimates due to the small number of cases in the tuning set.

**Figure 3.**
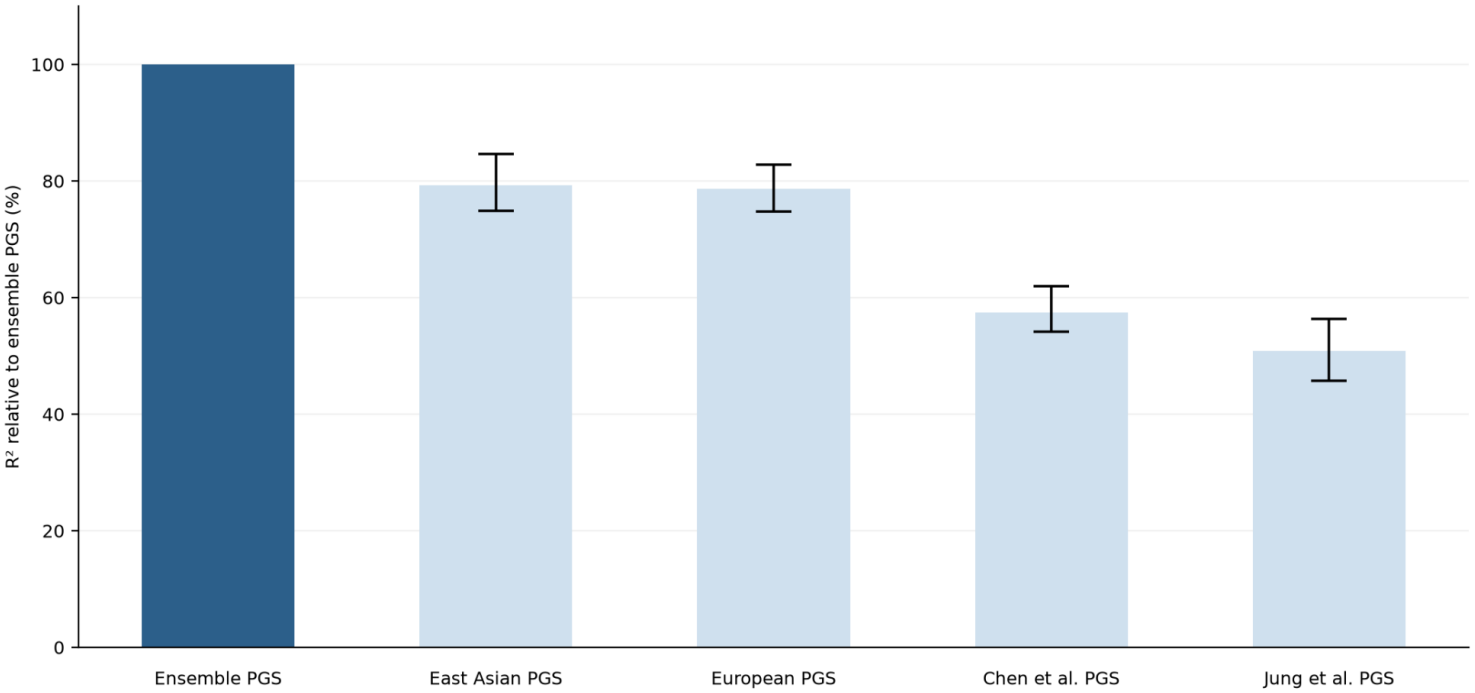
Comparison of ensemble, population-specific, and external PGS models averaged across phenotypes. For each phenotype, R^2^ estimates from the two cohorts were combined using inverse-variance weighting and expressed relative to the ensemble PGS. The ratios were averaged across phenotypes weighted by effective sample size. Averages for Chen et al. and Jung et al. include only the phenotypes for which they developed a PGS (**Methods**). The Jung et al. asthma model was not evaluated in the UK Biobank because of overlap between the UK Biobank validation cohort and the model’s training data.

Having demonstrated that our ensemble PGS shows improved prediction performance across multiple phenotypes, we evaluated the ability of our PGS to identify at-risk individuals at clinically meaningful odds ratios. For each disease, we identified individuals in the top decile of the PGS distribution and estimated their elevated risk of disease compared to those in the remaining 90%. We estimated odds ratios in All of Us and UK Biobank separately and meta-analyzed results to improve estimation precision (**Figure 4**; **Methods**). The meta-analyzed odds ratios for the ensemble score ranged from 1.7 for asthma to 3.4 for breast cancer and were significantly greater than 1 for all seven diseases. For the six diseases other than asthma, individuals in the top decile had approximately three times the odds of disease compared with those in the remaining 90%.

**Figure 4.**
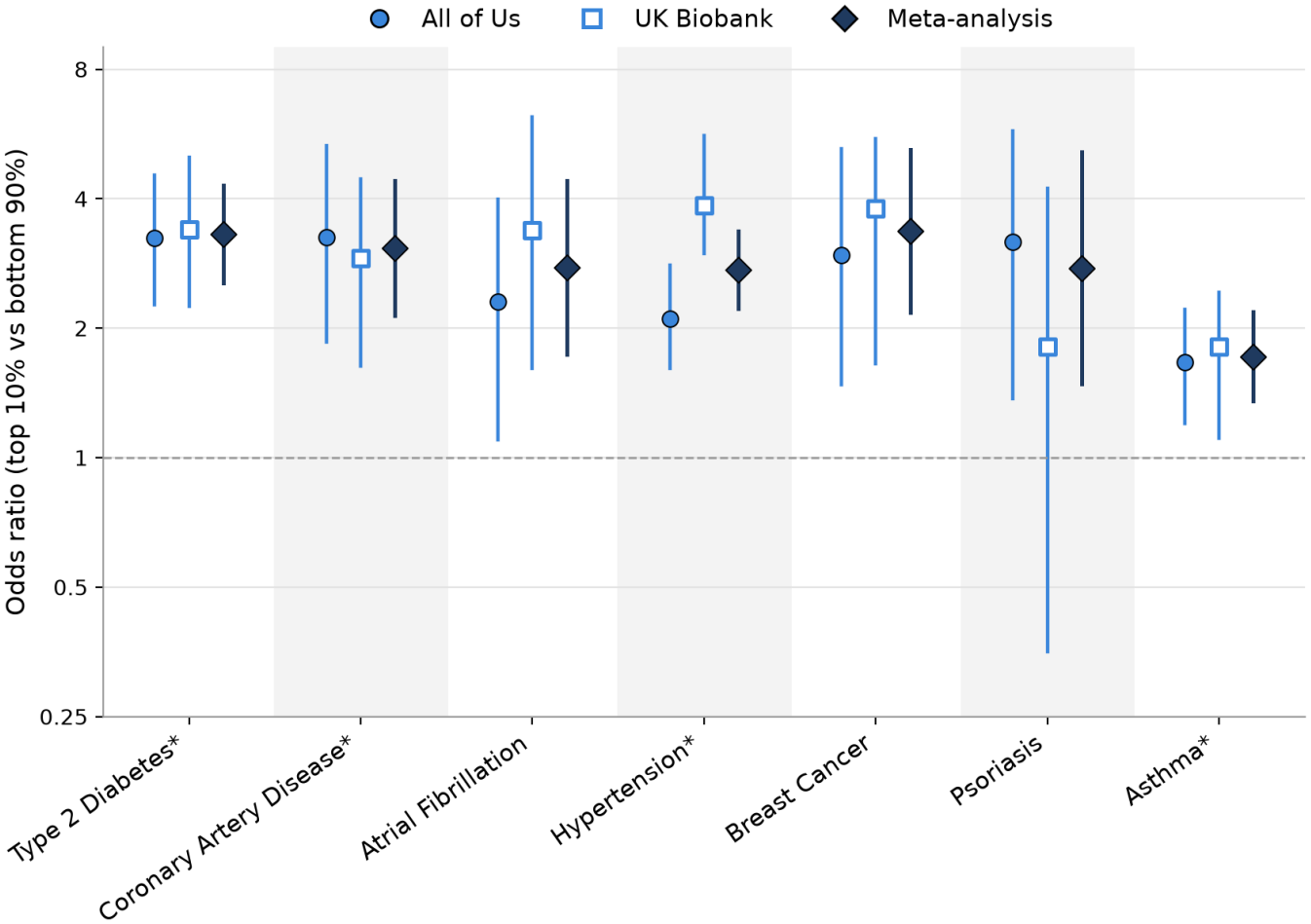
Odds ratios for ensemble PGS models in East Asian participants. For each disease, odds ratios compare the odds of disease among individuals in the top 10% of the ensemble PGS distribution with those in the remaining 90%. Odds ratios were estimated separately in All of Us (filled circles) and UK Biobank (open squares) and then meta-analyzed across cohorts (filled diamonds) using fixed-effect inverse-variance meta-analysis of the log odds ratios. Scores were adjusted for the covariates described in **Methods** before standardization. Points show the odds ratios, and bars show the 95% confidence intervals. The y-axis is on a log scale, and the dashed line marks an odds ratio of 1. Asterisks mark traits whose models were built from summary statistics augmented with auxiliary continuous traits using MTAG.

## Discussion

In this study, we leveraged some of the largest GWAS datasets from European and East Asian ancestries in conjunction with state-of-the-art statistical methods to develop PGS in the East Asian population. By combining large-scale GWAS meta-analysis, multi-trait analysis, and SBayesRC, we constructed strong population-specific PGS. Ensembling these scores in independent East Asian samples further improved PGS, demonstrating consistently and substantially improved predictive performance relative to the population-specific scores and existing published benchmarks. Our analysis also demonstrated the ability of these ensemble scores to identify individuals at substantially elevated disease risk, suggesting potential clinical relevance for individuals of East Asian ancestry.

Our results also provide important insights into when cross-ancestry ensembling improves predictive performance. As demonstrated in **Supplementary Note 2**, the potential benefit of ensemble learning depends on the relative predictive performance of the two population-specific scores and their correlation. When one score substantially outperforms the other, ensembling offers little additional benefit. Conversely, when the scores have similar predictive performance, combining them can yield substantial improvements. This suggests a sweet spot for ensembling as population-specific GWAS grow. Initially, PGS derived from the target population may be too weak to contribute meaningful additional information. But as their predictive performance approaches that of European-derived scores, ensembling becomes increasingly beneficial. Eventually, as population-specific scores become substantially more predictive, the benefits of ensembling will diminish.

Our empirical results are consistent with this framework. In the All of Us and UK Biobank East Asian validation cohorts, correlations between the European- and East Asian-derived scores ranged from 0.45 to 0.67, indicating that the weaker score must achieve roughly half to two-thirds of the stronger score’s predictive correlation to contribute additional information. For phenotypes such as body-mass index, type 2 diabetes, hypertension, and asthma, the two scores had similar predictive performance, and ensembling produced substantial gains. Conversely, for coronary artery disease, atrial fibrillation, and psoriasis, the East Asian scores were substantially weaker, leaving little potential benefit from ensembling. In these cases, the ensemble score sometimes underperformed the European-derived score, likely reflecting noise in the estimated ensemble weights due to limited tuning sample sizes. These findings suggest that several phenotypes are currently within the sweet spot for ensembling, while others may benefit more from larger East Asian GWAS.

Ideally, we would be able to identify phenotypes within the sweet spot before investing time and effort in developing population-specific PGS. In **Supplementary Note 2**, we illustrated how ensembling gains can be estimated using publicly available PGS. We hope this technique will make it easier to apply cross-ancestry ensembling to other populations and phenotypes by reducing the need for trial and error. Extending this approach will also depend on the accessibility of GWAS resources. Our analysis benefited from publicly available summary statistics, highlighting the importance of developing comparable infrastructure for other populations, such as South Asian populations, where biobanking resources remain relatively fragmented. ^40^

Several limitations should be considered when interpreting our results. First, the relatively small East Asian tuning and validation cohorts limited the precision of our performance estimates and ensemble weights, particularly for binary phenotypes with fewer cases. ^41^ This likely contributed to instances where ensembling underperformed the stronger population-specific score, despite the theoretical potential for improvement. Second, our liability-scale R^2^ estimates relied on approximate disease prevalence estimates for East Asian populations, introducing uncertainty into their values. However, the relative ordering of models remains unaffected because the same prevalence assumptions were used for all models. Finally, our analysis focused on ensembling population-specific scores constructed using SBayesRC, which we selected for its interpretability and strong predictive performance relative to existing methods.^23^ However, different PGS construction methods make distinct assumptions about genetic architecture, and no single method consistently outperforms others across phenotypes. Consequently, ensembling scores across both ancestries and construction methods may capture complementary information and yield further improvements in predictive performance. ^26,42^

In conclusion, we developed PGS that, to our knowledge, achieve the strongest predictive performance reported to date for several complex traits and diseases in individuals of East Asian ancestry.^20,21^ By integrating large-scale GWAS datasets, modern PGS construction methods, and cross-ancestry ensembling, we demonstrate that substantial improvements are possible even with the relatively limited East Asian GWAS resources currently available. Our findings establish a practical framework for extending these advances to other underrepresented populations.

## Methods

### Cohort description

GWAS summary statistics used for PGS construction were obtained from multiple published studies and biobanks, as detailed in **Supplementary Table 2**. Individual-level data from All of Us and UK Biobank were used to construct the population-specific cohorts used for PGS training, ensemble weight optimization, and evaluation. Below, we briefly describe these resources and the procedures used to define the analytic cohorts.

All of Us is one of the largest biomedical research cohorts in the US with a goal of enrolling one million participants. The program integrates extensive survey data, electronic health records, and genomic information generated through whole-genome sequencing (WGS). WGS data are available for approximately 414,840 participants. Three cohorts were derived from All of Us: an European GWAS set, an East Asian ensemble training set, and an East Asian validation set. The European GWAS set consists of the 302,714 participants assigned European ancestry by the All of Us genetic ancestry predictions. The East Asian cohort consists of the 9,151 participants whose All of Us-provided random-forest genetic ancestry prediction was East Asian with probability greater than 0.9. The ensemble training set comprises 70% of this cohort (N = 6,389) and the validation set the remaining 30% (N = 2,762). The same ensemble training and validation sets were used for all phenotypes. Sample sizes for each phenotype, after excluding participants with missing phenotype or covariate data, are given in **Supplementary Table 1**.

UK Biobank is a population-based prospective study of over 500,000 individuals aged 40-69 years in 2006-2010 from across the UK. Participants completed assessments of lifestyle, environmental exposures, medical history, and physical measures, with linkage to longitudinal health records and mortality data. UK Biobank phenotype data were extracted on 17 December 2021, and genotypes were from the v3 imputed release. Participants flagged by UK Biobank as heterozygosity or missingness outliers, or whose genetic sex did not match reported sex, were excluded. Two cohorts were then derived from the UK Biobank: an European GWAS set and an East Asian validation set. The European GWAS set consists of 402,186 White British participants with genotype data. The East Asian validation set consists of the 2,316 participants. Ancestry was determined using pgsc_calc, ^43^ not from any UK Biobank field. Participants were retained if their random-forest-predicted EAS ancestry probability was *≥* 0.9, based on genetic principal components projected onto the Human Genome Diversity Project^44^ and 1000 Genomes reference ^45^.

### GWAS approach

We performed GWAS in the European-ancestry subsets of All of Us and UK Biobank, and subsequently included them in the European-ancestry meta-analyses (**Supplementary Table 2**). The phenotype definitions are given in **Supplementary Table 5**. Both GWAS used REGENIE v4.1 ^46^, whose whole-genome regression accounts for relatedness and population structure, so related individuals were retained. East Asian participants were not included in GWAS, so the East Asian ensemble training and validation sets remain independent from GWAS samples. In both biobanks, REGENIE step 1 was fit on common LD-pruned variants with Hardy–Weinberg p *≥* 1 *×* 10^*−*15^ and 1,000-variant windows. In All of Us, step 1 used variants with MAF *≥* 0.05 and missingness *≤* 1%, LD-pruned at R^2^ < 0.5. In UK Biobank, step 1 used 551,137 HapMap3^47^ variants with MAF *≥* 0.01 and missingness *≤* 5%, LD-pruned at R^2^ < 0.9. In both biobanks, REGENIE Step 2 performed GWAS tests using variants from the SBayesRC ^23^ European imputed LD reference panel. Variants were required to have a minor allele count of at least 5 for association testing. Covariates included age, sex, age^2^, age *×* sex, and genetic principal components, with sex terms omitted for sex-specific phenotypes. In both cohorts, binary phenotypes were analyzed using REGENIE’s approximate Firth correction, and quantitative traits were rank-inverse-normal transformed. In All of Us, step 2 adjusted for the 16 genetic principal components provided by the cohort, excluding components 8 and 9 due to their high correlation (r = 0.993). The analysis in UK Biobank used the first 10 cohort-provided genetic principal components.

### Meta-analysis

For each phenotype, European and East Asian GWAS summary statistics were meta-analyzed separately in METAL^48^ using inverse-variance weighting. Before meta-analysis, every study was harmonized to GRCh37. Studies reported on GRCh38 were converted with pyliftover^49^ using the UCSC hg38ToHg19 chain file. Variants that failed to map, mapped to a non-autosomal chromosome, or mapped to the reverse strand were removed. Variants were then matched across studies by chromosome, position, and alleles. We removed variants with imputation INFO < 0.3 where an INFO measure was available, and variants failing study-provided QC flags. Where effect-allele frequencies were unavailable, they were taken from the SBayesRC European LD reference panel. Binary traits were meta-analyzed on the log odds ratio scale using effective sample sizes, and continuous traits were harmonized to standard-deviation units before meta-analysis. For phenotypes where a public meta-analysis already included UK Biobank participants, our UK Biobank GWAS was left out of that meta-analysis to avoid sample overlap (**Supplementary Table 2**). The effective sample size of each meta-analysis was computed as the total sample size summed across contributing studies for continuous traits and 4 / (1/N_cases + 1/N_controls) for binary traits.

### Multi-trait analysis

We applied MTAG to four phenotypes (i.e., type 2 diabetes, hypertension, coronary artery disease, and asthma) with well-established genetic correlates to improve GWAS power. We focused on continuous auxiliary phenotypes because they retain quantitative variation rather than reducing phenotypes to case-control status, potentially providing greater statistical power than binary phenotypes. We further restricted auxiliary phenotypes to those with GWAS summary statistics available from Biobank Japan, ensuring their availability for the East Asian analysis. We performed separate meta-analyses for each ancestry and each focal and auxiliary phenotype, then jointly analyzed the resulting summary statistics with MTAG within each ancestry (see **Supplementary Figure 1** for a diagram of the full pipeline). MTAG was run using 1000 Genomes LD references matched to each ancestry and was restricted to variants in the SBayesRC LD reference panel. We retained only the MTAG output for the focal phenotype and used it as input in PGS training. The auxiliary phenotypes used for each disease are listed in **Supplementary Table 6**.

### PGS construction

PGS were constructed from each population-specific meta-analysis separately using SBayesRC v0.2.6. For traits analyzed with MTAG, SBayesRC was run twice, once on the meta-analysis and once on the MTAG results, and both models were evaluated. Each fit used the imputed LD reference panel of the matching ancestry (7.36 million variants for European ancestry and 4.9 million for East Asian ancestry) together with the BaselineLD v2.2 functional annotations ^50^. SBayesRC’s standard tidy and impute-summary steps were run first, and the model was then fit with the default Markov chain Monte Carlo settings of 3,000 iterations with 1,000 burn-in.

Based on these models, we computed PGS values in the All of Us East Asian ensemble training cohort using PLINK 2^51^. For each trait, the European and East Asian PGS were then combined into an ensemble PGS. In the All of Us East Asian ensemble training set, the phenotypes and PGS were residualized on age, age^2^, sex, age *×* sex and the first 10 genetic principal components, and the residualized PGS were standardized to mean 0 and standard deviation 1. The ensemble score was computed as w *×* PGS_EAS_ + (1 *−* w) *×* PGS_EUR_, with PGS_EAS_ and PGS_EUR_ representing population-specific PGS. The weight w was determined by multiple linear regression of the residualized phenotype on both residualized PGS in the tuning set, with coefficients normalized to sum to 1. This maximizes the correlation between the ensemble score and the phenotype. The final weights are given in **Supplementary Table 7**. The chosen weights were applied unchanged in both East Asian validation cohorts. For traits analyzed with MTAG, the ensemble combined the PGS built from the MTAG results, and this MTAG-based ensemble is reported as the primary model regardless of its performance relative to the non-MTAG model, a choice made before evaluation. Results for the non-MTAG models are given in **Supplementary Table 4**.

### Evaluating PGS performance

PGS performance was evaluated in the East Asian validation cohorts of All of Us and UK Biobank. No participant in either cohort contributed to any GWAS used to build the PGS. Phenotype definitions are given in **Supplementary Table 5**, and the number of participants and cases for each trait in **Supplementary Table 1**.

For continuous traits, performance was measured as partial R^2^, the squared correlation between the residualized phenotype and the residualized PGS. For diseases, the same squared correlation was computed on the observed 0/1 scale and transformed to the liability scale^52^ using the sample prevalence in the validation cohort and a population prevalence for each disease (**Supplementary Table 8**). To summarize risk in individuals with high genetic predisposition, we calculated odds ratios for each disease, comparing the disease risk among participants in the top 10% of the ensemble PGS distribution with those in the bottom 90%. We then meta-analyzed the cohort-specific odd ratios to obtain a combined estimate for each disease.

Ideally, PGS performance metrics would reflect the population in which the scores will be applied. Because Orchid operates in the United States, this would require lifetime disease risk estimates for East Asian Americans, but such estimates are unavailable for most diseases because US lifetime-risk studies include few or no Asian participants, while estimates from East Asian countries reflect different environmental exposures. We therefore took the East Asian and European values for each disease from the same source. Where the source reports a figure for Asian Americans (hypertension, breast cancer, psoriasis and asthma), we used it. Where it does not (coronary artery disease, atrial fibrillation and type 2 diabetes), the East Asian value was set equal to the European value. Because the population prevalence rescales the R^2^ of every model for a disease by the same factor, comparisons between models are not affected by this choice.

We obtained 95% confidence intervals from 1,000 bootstrap resamples of the validation cohort, as the 2.5th and 97.5th percentiles of each metric, with the ensemble weight and covariate adjustment held fixed. In All of Us, when a resample produced an empty cell in the 2 *×* 2 table, 0.5 was added to all four cells (Haldane–Anscombe correction). No such correction was applied in UK Biobank.

We compared the performance of the ensemble PGS with its constituent population-specific SBayesRC models and published PGS from Chen et al. ^20^ and Jung et al. ^21^ All models were evaluated in the same East Asian validation cohorts from All of Us and UK Biobank, where applicable. We did not evaluate the asthma PGS from Jung et al. on the UK Biobank because it was trained on the Global Biobank Meta-analysis Initiative East Asian cohort, which overlaps with our validation cohort.

We computed relative performance separately using R^2^ estimates from All of Us, the UK Biobank, and a meta-analysis of both. For the meta-analysis, R^2^ estimates were inverse-variance weighted across the two cohorts. For each phenotype, we divided the PGS’s R^2^ by the R^2^ of the corresponding ensemble PGS. Each comparison was restricted to the phenotypes in both of the two sets of PGS. Each phenotype was weighted by its effective sample size across the relevant validation cohorts.

### Additional details on the existing East Asian PGS models

Chen et al. trained PGS using five single-trait methods (LDpred2, Lassosum2, PRS-CS, SBayesR, and MegaPRS) and, for phenotypes in genetically correlated clusters, a multi-trait method (PRSmix+). They evaluated these models in a held-out validation set from Taiwan Precision Medicine Initiative and reported the performance of each. For each phenotype, we selected the Chen et al. model that performed best in their validation set (PRSmix+ for body-mass index, type 2 diabetes, hypertension, and psoriasis, and LDpred2 for the remaining phenotypes). The exception was height, for which we used their second-best model (LDpred2) because the published weights of their best model (PRS-CS) appear to be corrupted. These two height models performed similarly in their validation set (R^2^ of 0.227 and 0.237, respectively). Chen et al. did not develop a PGS for asthma. Performance of all Chen et al. models on our validation cohorts is reported in **Supplementary Data 4**.

Jung et al. developed PGS using three single-population methods (PRS-CS, LDpred2 and Lassosum) and two cross-population methods (PRS-CSx and CT-SLEB). The single-population models used East Asian GWAS summary statistics, primarily from Biobank Japan, while the cross-population models additionally incorporated European GWAS summary statistics, primarily from UK Biobank, supplemented by GWAS from other studies. These covered five overlapping phenotypes (body-mass index, coronary artery disease, type 2 diabetes, hypertension, and asthma). For each phenotype, we used their best-performing PGS, which in all cases was a cross-population PGS. We downloaded the models from PGS Catalog. ^43^ Jung et al.’s obesity PGS was trained to predict obesity, but we evaluated its performance in predicting continuous body-mass index. We excluded their asthma PGS from the UK Biobank comparison because the UK Biobank participants were included in its training data. Performance results for all evaluated models are reported in **Supplementary Table 4**.

## Data Availability

Individual-level data are available to approved researchers through UK Biobank and the All of Us Research Program Researcher Workbench (Controlled Tier, version 9). Sources of GWAS summary statistics are detailed in Supplementary Data 2. PGS evaluation results are provided in the supplementary materials. The PGS weights are proprietary to Orchid Health and are not publicly available.

## Competing interests

All authors are employees and stockholders of Orchid Health.

## Author contributions

T.G. conceived and designed the study, developed the analytical methodology, performed the analyses, and drafted the manuscript. Y.X. supervised the study and reviewed and edited the manuscript. N.S. reviewed and edited the manuscript.

## Acknowledgments

This research has been conducted using the UK Biobank Resource under Application Number 80545. This work uses data provided by patients and collected by the NHS as part of their care and support. We gratefully acknowledge the UK Biobank and All of Us participants for their contributions, without whom this research would not have been possible. We also thank the National Institutes of Health’s All of Us Research Program for making available the participant data examined in this study. We also thank the participants and investigators of the Taiwan Precision Medicine Initiative, Biobank Japan, China Kadoorie Biobank, Korean Genome and Epidemiology Study, Million Veteran Program, FinnGen study, and the Estonian Biobank.

The breast cancer genome-wide association analyses for BCAC and CIMBA were supported by Cancer Research UK (PPRPGM-Nov20\100002, C1287/A10118, C1287/A16563, C1287/A10710, C12292/A20861, C12292/A11174, C1281/A12014, C5047/A8384, C5047/A15007, C5047/A10692, C8197/A16565) and the Gray Foundation, The National Institutes of Health (CA128978, X01HG007492-the DRIVE consortium), the PERSPECTIVE project supported by the Government of Canada through Genome Canada and the Canadian Institutes of Health Research (grant GPH-129344) and the Ministère de l’Économie, Science et Innovation du Québec through Genome Québec and the PSRSIIRI-701 grant, the Quebec Breast Cancer Foundation, the European Community’s Seventh Framework Programme under grant agreement n° 223175 (HEALTH-F2-2009-223175) (COGS), the European Union’s Horizon 2020 Research and Innovation Programme (634935 and 633784), the Post-Cancer GWAS initiative (U19 CA148537, CA148065 and CA148112 - the GAME-ON initiative), the Department of Defence (W81XWH-10-1-0341), the Canadian Institutes of Health Research (CIHR) for the CIHR Team in Familial Risks of Breast Cancer (CRN-87521), the Komen Foundation for the Cure, the Breast Cancer Research Foundation and the Ovarian Cancer Research Fund. All studies and funders are listed in Zhang H et al (Nat Genet, 2020).

Data on glycaemic traits have been contributed by MAGIC investigators and have been downloaded from www.magicinvestigators.org”

## Notes

### Author Declarations

This study analyzed de-identified data from the UK Biobank and the All of Us Research Program. The North West Multi-centre Research Ethics Committee gave ethical approval for the UK Biobank (reference 21/NW/0157), and data were accessed under Application Number 80545. The All of Us Institutional Review Board gave ethical approval for the All of Us Research Program. All participants provided informed consent.

