## Supplementary Notes for "Ensemble learning substantially improves genetic risk prediction in East Asians"

#### Supplementary Note 1. Sensitivity Analysis of Ensembling Without MTAG

One of the main findings of this study is that many East Asian phenotypes are currently in the sweet spot for cross-ancestry ensembling, where combining ancestry-specific PGS substantially improves predictive performance. One might ask whether our findings depend on our use of MTAG. To address this question, we repeated our analyses using PGS constructed without MTAG. Without MTAG, ensembling improved predictive performance by 21.0% in UK Biobank and 32.7% in All of Us, only slightly below the gains of 26.2% and 34.4% achieved with MTAG. The figures and tables from the main text's **Results** section are reproduced without MTAG in **Supplementary Figures 2-4** and **Supplementary Table 9**.

### Supplementary Note 2. When does ensembling improve prediction?

#### Ensembling gains vary across phenotypes

The ensemble PGS outperformed the European and East Asian PGS on average, but the change in $R^2$ varied substantially across phenotypes. In All of Us, it ranged from $-14.7\%$ (psoriasis) to $+28.3\%$ (asthma), and in the UK Biobank, it ranged from $-34.4\%$ (psoriasis) to $+20.1\%$ (BMI). Much of this variation might have been predicted. The $R^2$ gain from ensembling strongly correlates with the ratio $k = r_{\text{weaker}}/r_{\text{stronger}}$ (**Supplementary Figure 5**), where weaker and stronger refer to the population-specific PGS with lower and higher $R^2$, respectively. In this note, we derive a simple formula relating $k$ to the maximum $R^2$ gain from ensembling ($\max(\Delta R^2)$). Letting $\rho$ denote the correlation between the two population-specific PGS, we show that $\max(\Delta R^2) = (k - \rho)^2/(1 - \rho^2)$ when $k > \rho$ and that ensembling is unlikely to improve performance when $k < \rho$.

#### Deriving the formula

To derive the formula, consider two PGS standardized to unit variance, $S_A$ and $S_B$. We construct the ensemble PGS in a tuning cohort by regressing the phenotype on the two PGS. The phenotypic variance explained by this regression is known as the squared multiple correlation coefficient. When calculated in the validation cohort, this coefficient represents an upper bound on the ensemble $R^2$. The observed $R^2$ is generally lower because the ensemble weights are optimized in the tuning cohort rather than the validation cohort.

Now let the correlation between the two PGS and the phenotype be denoted by $r_A$ and $r_B$, and their correlation between the two PGS by $\rho$. The squared multiple correlation coefficient is given by:

$$R^2_{\max} = \frac{r_A^2 + r_B^2 - 2\rho\, r_A r_B}{1 - \rho^2}.$$

From this equation, we can derive how much ensembling improves performance. Without loss of generality, assume $r_A > r_B$, and define $k = r_B/r_A$. Then the relative improvement of the ensemble PGS can be written as:

$$\max(\Delta R^2) = \frac{R^2_{\max}}{r_A^2} - 1 = \frac{(k - \rho)^2}{1 - \rho^2}.$$

This formula is only sensible when $k > \rho$. When $k < \rho$, ensembling could theoretically improve upon $S_A$ by assigning $S_B$ a negative weight. In practice, we only expect $k$ to be less than $\rho$ when the uncertainty in the estimated ensemble weights is large relative to $r_B$.

#### Empirical results and the sweet spot

The derived formula predicts a sweet spot as $k$ approaches one. In this sweet spot, ensembling substantially outperforms both the individual East Asian and European PGS, with $R^2$ gains as large as 33% for $\rho = 0.5$ (**Supplementary Figure 6**). As East Asian PGS catch up to European scores, more phenotypes will enter this sweet spot, and as East Asian PGS surpass European scores, phenotypes will start exiting this sweet spot.

We checked whether the sweet spot appears in our empirical results. In each of the two validation cohorts, we estimated $k$ and $\rho$ and used them to estimate $\max(\Delta R^2)$ and compared it to the observed ensembling gains (**Supplementary Table 10**). The values of $k$ ranged from 0.27 to 0.98, $\rho$ from 0.45 to 0.67, and $\max(\Delta R^2)$ from 0% to 29.3%. The sweet spot does indeed show up. Phenotypes where the East Asian PGS were substantially weaker than their European counterparts saw little to no benefit from ensembling. For psoriasis, $k$ was at or below $\rho$ in both cohorts, and the ensemble PGS underperformed the European PGS by 14.7% and 34.4% in All of Us and the UK Biobank, respectively. For coronary artery disease, $k$ was only slightly above $\rho$ and lost 4.7% and 12.3%, respectively. Phenotypes where the two population-specific PGS performed similarly saw large gains. Body-mass index, type 2 diabetes, and hypertension all had $k$ of at least 0.93 in both cohorts and had observed $R^2$ gains from 12.4% to 24.8%. For height, $k$ was smaller because its East Asian PGS more substantially outperformed its European PGS. Ensembling yielded smaller gains of 7.5% and 4.1% in All of Us and the UK Biobank, respectively, showing that the sweet spot begins to close as East Asian PGS start outperforming their European counterparts.

#### Predicting ensemble gains

In practice, we hope the derived formula will be used to quickly identify phenotypes that could benefit from population-specific ensembling. Performing comprehensive GWAS meta-analyses requires substantial time and effort, and predicting the gains from ensembling in advance could help determine which phenotypes are worth pursuing.

One approach is to estimate $\max(\Delta R^2)$ using publicly available PGS with reported performance. To test this approach, we calculated $k$ and $\rho$ using the European and external East Asian PGS from our main analysis. We used the $R^2$ values reported by Chen et al.[1] and Jung et al.[2] to identify the best-performing East Asian PGS for each phenotype. We evaluated our European PGS in a European UK Biobank validation cohort and attenuated the observed $R^2$ to account for the expected loss in predictive performance on East Asians.[3] We converted all $R^2$ to the liability scale before calculating $k$. We then calculated $\rho$ as the correlation between the two PGS in the East Asian cohort of the 1000 Genomes Project.[4]

These predicted gains would have identified the phenotypes least likely to benefit from ensembling. The three phenotypes with the lowest predicted gains (atrial fibrillation, coronary artery disease, and psoriasis) were the same three that did not benefit from ensembling in our main analysis (**Supplementary Table 11**). No gain was predicted for coronary artery disease and psoriasis, and only a small gain was predicted for atrial fibrillation. The remaining six phenotypes had predicted $R^2$ gains of at least 7.9% from ensembling, and their observed gains ranged from 5.7% to 32.9%.

The predictions were not perfect. Our formula does not predict negative gains, which we saw for the bottom three phenotypes due to imprecisely estimated ensemble weights. Asthma and hypertension benefited more from ensembling than predicted because the actual $k$ was larger than the estimates obtained using publicly available East Asian PGS. For hypertension, $k$ was larger because our East Asian PGS substantially outperformed the publicly available PGS. For asthma, the European PGS performed worse in East Asian individuals than predicted by the attenuation factor. Despite these limitations, this method of quickly predicting gains would have helped identify phenotypes most likely to benefit from ensembling.
