## Supplementary Figures for "Ensemble learning substantially improves genetic risk prediction in East Asians"

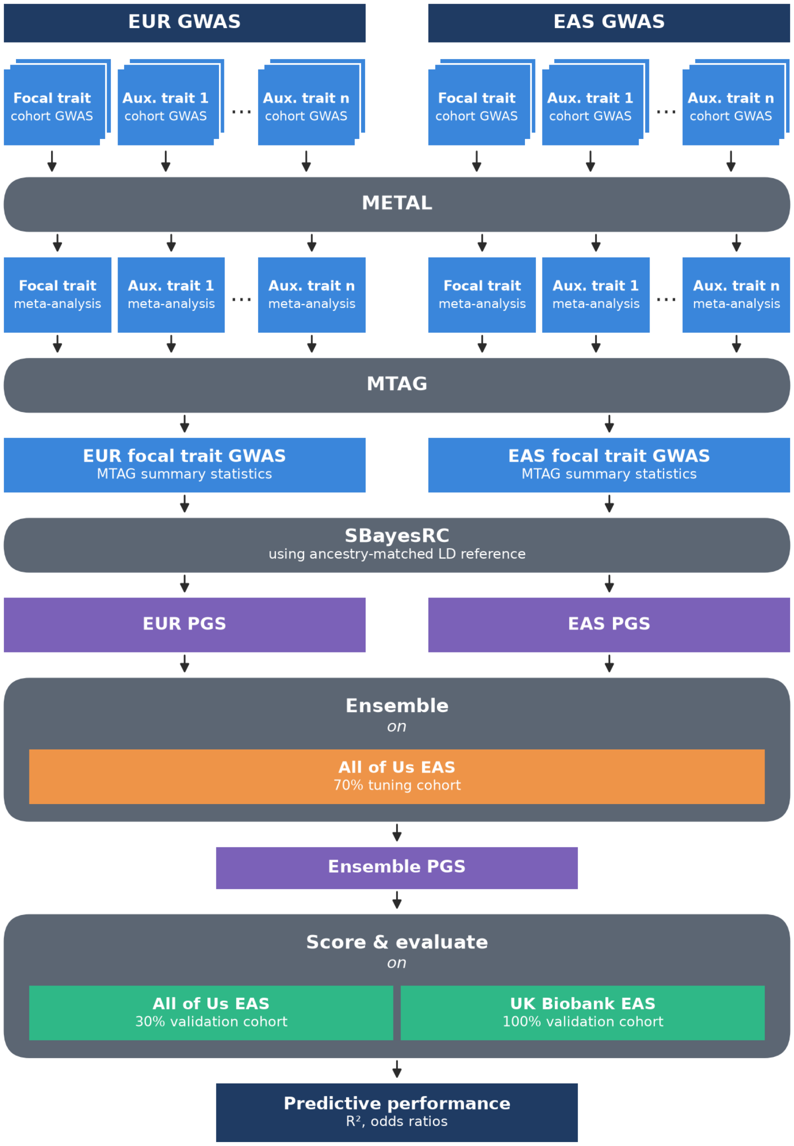


**Supplementary Figure 1. MTAG-enhanced PGS development workflow.** European and East Asian GWAS were meta-analyzed separately for both focal and auxiliary phenotypes. The meta-analyses were grouped by ancestry and focal phenotype (**Supplementary Table 6**) and jointly analyzed using MTAG. The resulting summary statistics for the focal phenotype were then used as input to SBayesRC. Subsequent PGS construction, ensembling, and evaluation followed the workflow shown in **Figure 1**.

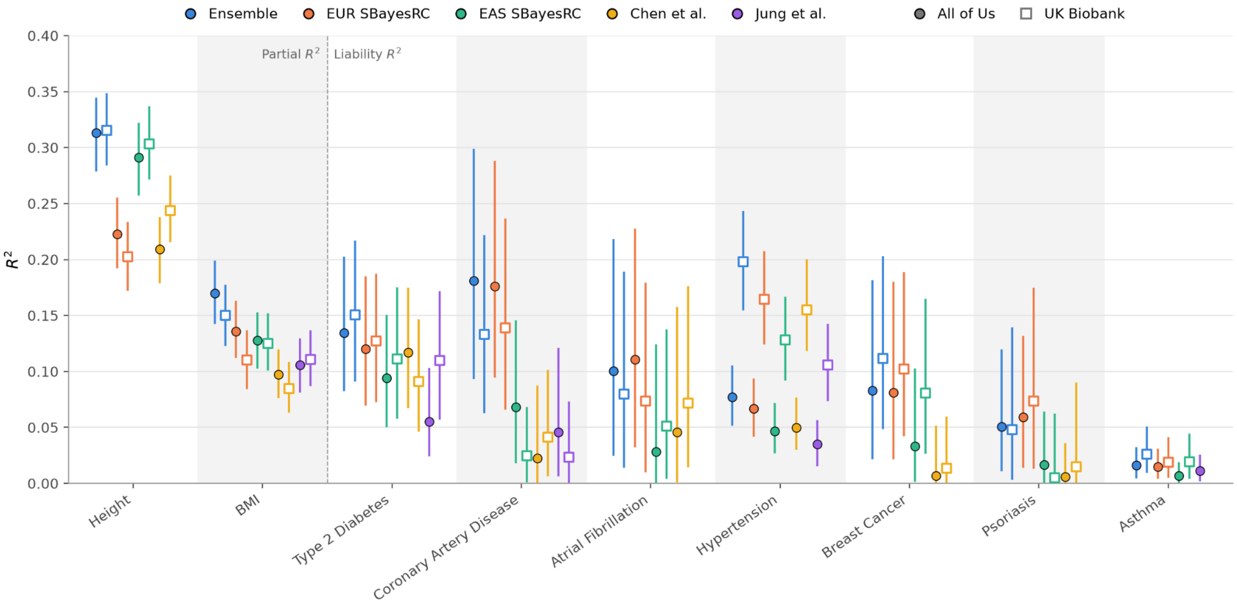


**Supplementary Figure 2. Comparison of ensemble, population-specific, and external PGS models (without MTAG).** PGS $R^2$ values in the All of Us East Asian validation cohort and UK Biobank East Asian cohort are shown as filled circles and open squares, respectively. Intervals illustrate 95% bootstrap confidence intervals. We report partial $R^2$ for continuous traits and liability-scale $R^2$ for binary traits. For each phenotype, we show the selected Chen et al.[1] and Jung et al.[2] models as described in **Methods**. Chen et al. did not develop a PGS for asthma, and Jung et al. developed PGS for only five of our phenotypes. The Jung et al. asthma model was not evaluated in the UK Biobank because of overlap between the UK Biobank validation cohort and the model's training data. For this analysis, PGS developed without MTAG were used in place of the PGS constructed using MTAG in the main analysis (**Supplementary Table 4**).

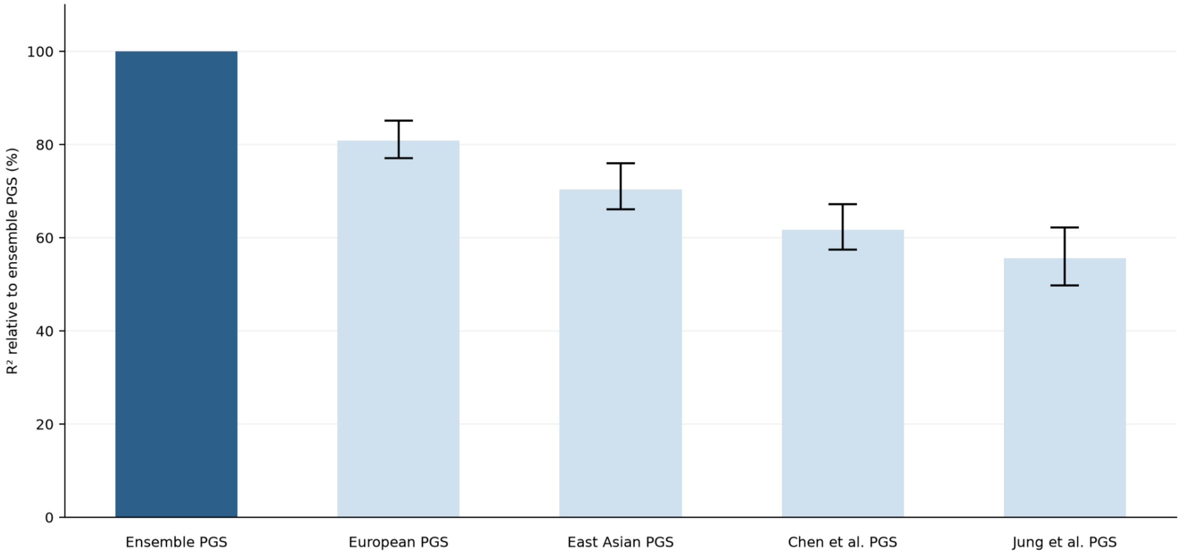


**Supplementary Figure 3. Comparison of ensemble, population-specific, and external PGS models averaged across phenotypes (without MTAG).** For each phenotype, $R^2$ estimates from the two cohorts were combined using inverse-variance weighting and expressed relative to the ensemble PGS. The ratios were averaged across phenotypes weighted by effective sample size. Averages for Chen et al. and Jung et al. include only the phenotypes for which they developed a PGS (**Methods**). The Jung et al. asthma model was not evaluated in the UK Biobank because of overlap between the UK Biobank validation cohort and the model's training data. For this analysis, PGS developed without MTAG were used in place of the PGS constructed using MTAG in the main analysis (**Supplementary Table 4**).

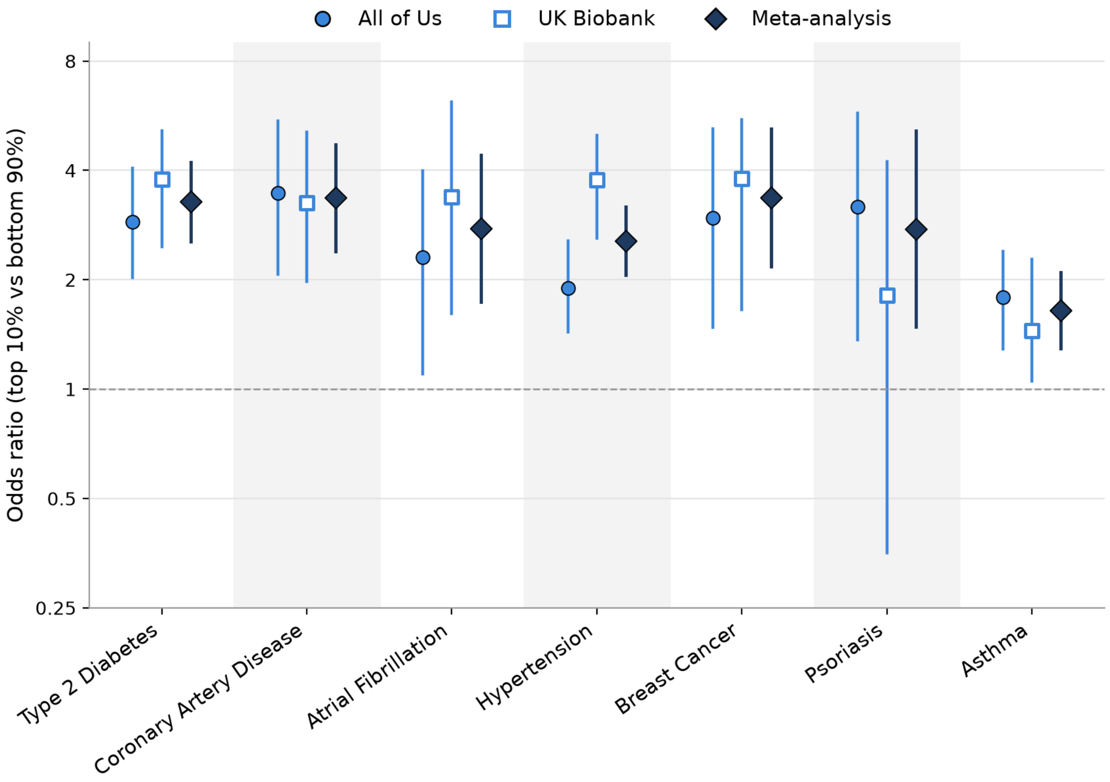


**Supplementary Figure 4. Odds ratios for ensemble PGS models in East Asian participants (without MTAG).** For each disease, odds ratios compare the odds of disease among individuals in the top 10% of the ensemble PGS distribution with those in the remaining 90%. Odds ratios were estimated separately in All of Us (filled circles) and UK Biobank (open squares) and then meta-analyzed across cohorts (filled diamonds) using fixed-effect inverse-variance meta-analysis of the log odds ratios. Scores were adjusted for the covariates described in Methods before standardization. Points show the odds ratios, and bars show the 95% confidence intervals. The y-axis is on a log scale, and the dashed line marks an odds ratio of 1. For this analysis, PGS developed without MTAG were used in place of the PGS constructed using MTAG in the main analysis (**Supplementary Table 4**).

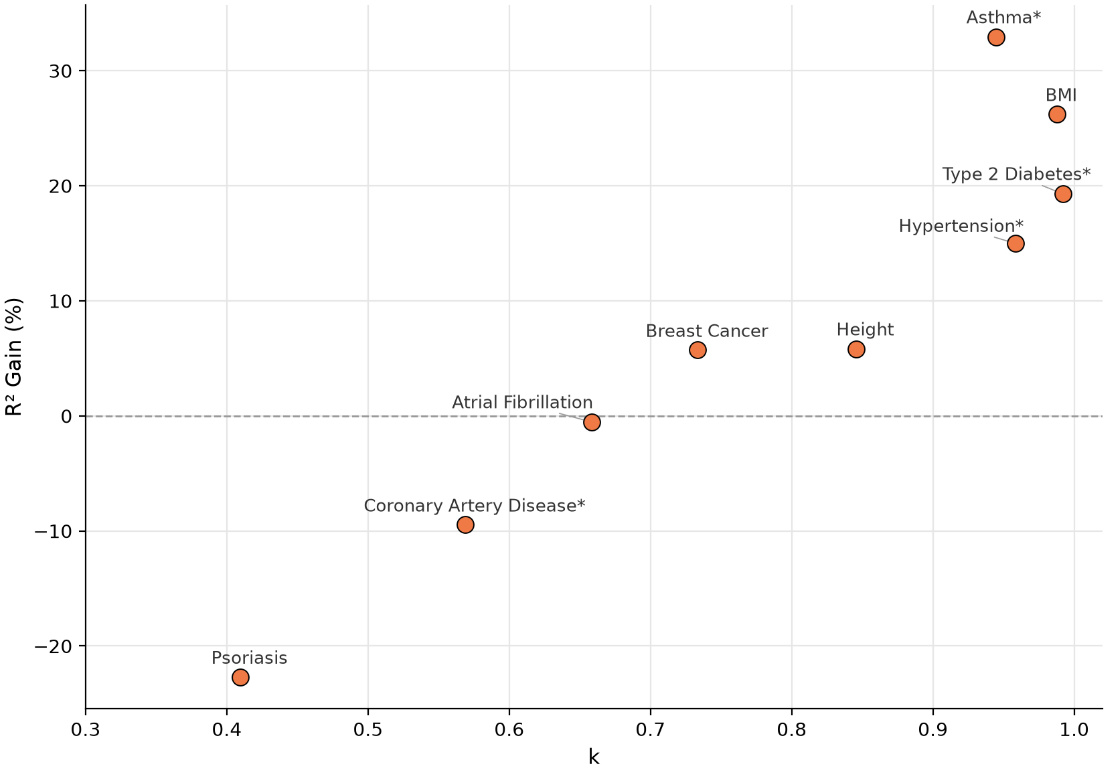


**Supplementary Figure 5. Ensembling gains as a function of population-specific PGS $R^2$ ratio.** The x-axis shows $r_{\text{weaker}}/r_{\text{stronger}}$ for the two population-specific PGS. The y-axis shows the $R^2$ gain of the ensemble PGS over the stronger of the two population-specific PGS. $R^2$ values were estimated separately in All of Us and the UK Biobank and then meta-analyzed using fixed-effect inverse-variance meta-analysis. Points represent individual phenotypes. Asterisks indicate phenotypes whose GWAS summary statistics were augmented using MTAG.

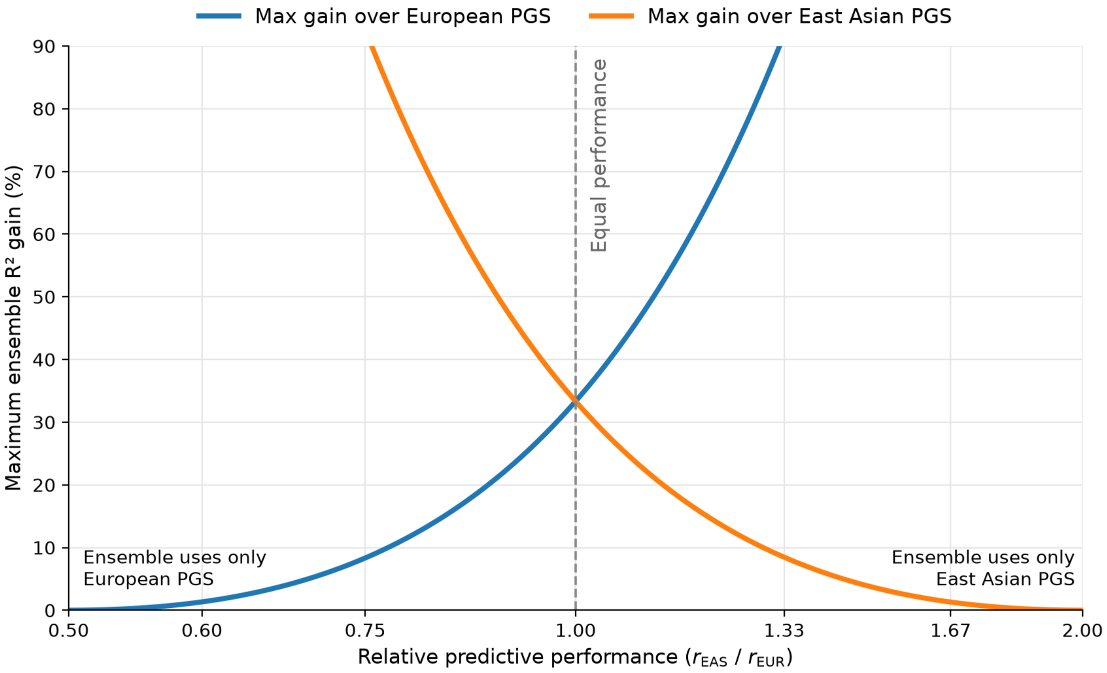


**Supplementary Figure 6. Theoretical ensembling gains ($\rho$ = 0.5).** Theoretical gain calculated using $(k - \rho)^2/(1 - \rho^2)$. The blue line sets $k = r_{\mathrm{EAS}}/r_{\mathrm{EUR}}$, and the orange line sets $k = r_{\mathrm{EUR}}/r_{\mathrm{EAS}}$. The $\rho$ value depends on the phenotype and PGS. Here, we set $\rho = 0.5$ for illustrative purposes.
